# Expanded Gene Inclusion Increases Detection of Clinically Actionable Disease Risk in Newborn Sequencing: Findings from the BabySeq Project

**DOI:** 10.64898/2026.12.08.26369289

**Authors:** Anna Nagy, Jose Manuel Gonzalez de Aledo-Castillo, Bethany Zettler, Thomas Minten, Kalotina Machini, Lisa Mahanta, Kimberly J. O’Brien, BabySeq Project Team, Ingrid A. Holm, Nina B. Gold, Robert C. Green, Matthew S. Lebo, Hana Zouk

## Abstract

Genomic newborn screening (gNBS) expands on conventional newborn screening (NBS) through the application of genomic technologies to identify genetic disease risk during infancy. Most gNBS initiatives rely on predefined gene lists with established childhood actionability. The BabySeq Project broadens this scope by reporting monogenic disease risk (MDR) and carrier status in an expanded gene set associated with childhood-onset or childhood-actionable conditions plus select actionable adult-onset disorders recommended as secondary findings. This approach is made possible through a framework that evaluates genes in real-time, rather than relying on a predefined gene list. Here, we assess the incremental yield of this approach compared to limited panel approaches and whether these additional findings meet emerging reportability criteria.

A total of 263 infants from eight pediatric sites underwent genome sequencing. MDR findings were identified in 29 (11.0%) infants, with at least one carrier status variant in 90.5%. When compared with 25 previously described gNBS panels, 58.6% of infants with MDRs would have been missed by the majority (72%) of panels, with 20.7% missed by all. Evaluation of the MDR genes against reportability criteria proposed by the International Consortium on Newborn Screening (ICoNS) found that 93.3% met criteria for return. Importantly, all MDR genes absent from other evaluated gNBS panels met criteria.

Throughout the study, 1,035 unique genes were detected and curated for gene-disease association strength, with 26% upgraded to reportable after curation.

Overall, these findings demonstrate that a dynamic, expanded gNBS strategy increases detection of infants with clinically-relevant genetic risk compared to panel-based approaches.

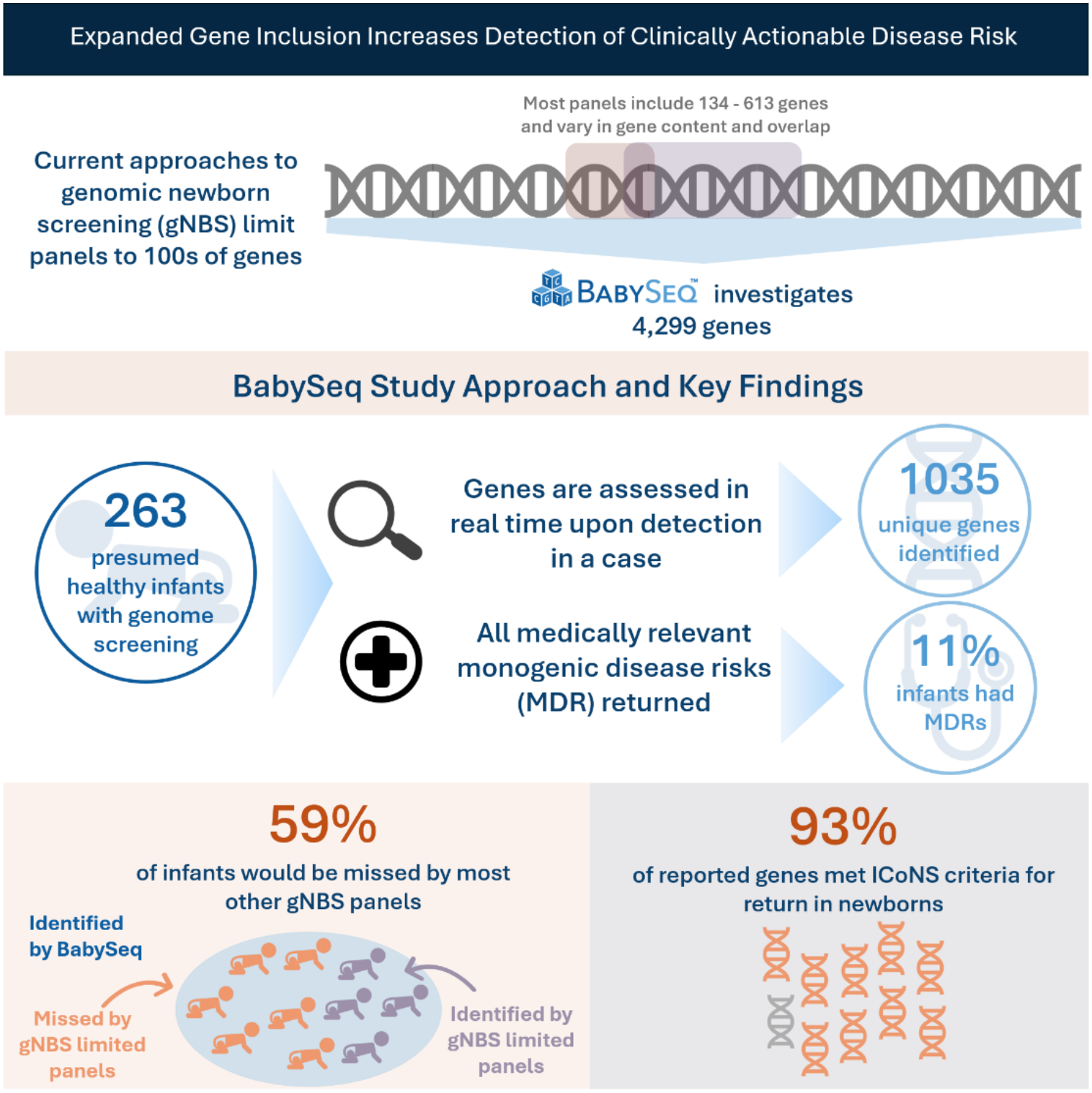
Graphical Abstract.

## Introduction

Genomic screening of presumably healthy individuals can identify genetic disease risks before symptom onset, allowing for early intervention or monitoring and improvement of outcomes^1–3^. Newborn screening (NBS) shares similar goals to reduce morbidity and mortality in infants through the early detection of treatable conditions^4^. With recent technological advances, the use of genomic sequencing as a first-tier test in NBS, referred to as genomic newborn sequencing (gNBS), is increasingly being explored by numerous public, private, and commercial efforts^2^. Similar to conventional NBS, gNBS initiatives are typically limited to a preset list of conditions and genes, with gene inclusion ranging from 134 to 613 genes^5^. The selection of conditions for conventional NBS traditionally follows the Wilson and Jungner criteria^6,7^, which focuses on diseases that are well characterized and for which effective treatments are available. Adaptation of these principles to gNBS remains an area of active discussion, resulting in the list of conditions included across gNBS programs to be highly heterogeneous. To address this need, a recent consensus guideline from the International Consortium on Newborn Sequencing (ICoNS) adapted the Wilson and Jungner principles to the context of gNBS, outlining principles to inform gene selection for gNBS within a population health screening framework^8^.

Genome sequencing, however, allows for a more expansive set of disease-associated genes to be interrogated than is possible with limited predefined panels. It is currently unclear whether the additional findings from such a broad approach fit within population health screening frameworks or if such an expanded approach is feasible from a resource perspective. The BabySeq Project is a multi-site randomized clinical trial (ClinicalTrials.gov: NCT05161169) that explores the use of comprehensive genomic sequencing in newborns and infants by returning all medically relevant monogenic findings with disease onset or clinical management implications in childhood, including carrier status for recessive conditions. With its beginning set of 4,299 genes, it provides an opportunity to evaluate the feasibility and impact of an expanded approach to gNBS^9^.

Here, we present this unique BabySeq approach, which applies active, real-time curation at the gene and variant level to reduce unnecessary up-front time and resources. We also evaluate the incremental yield of this expanded gNBS approach by comparing monogenic disease risk (MDR) and carrier status findings identified in infants from the BabySeq project with those that would have been detected using previously implemented panels. We further compare these additional findings to the ICoNS criteria to determine whether they meet proposed gNBS reportability criteria. Together, these analyses explore if an expanded gNBS approach can effectively and at-scale capture genetic risk meeting emerging screening criteria that is missed by more limited panel approaches.

## Methods

### Study Recruitment and Design

Full details of recruitment, randomization, and study design for the second iteration of the BabySeq Project have been described previously^9^. Briefly, participants were recruited from eight pediatric clinical care sites across the United States (Boston Children’s Hospital, Children’s Minnesota, Corewell Health, Icahn School of Medicine at Mount Sinai, Stanford University, University of Alabama, University of Miami, and University of Wisconsin). Recruitment focused on the enrollment of ethnically diverse populations^9^. Eligible participants were infants under one year of age at the time of recruitment whose parents provided informed consent. A total of 625 individuals were enrolled across the eight sites, of whom 263 were randomized to the sequencing arm and underwent genome screening (GS) interpretation via the Mass General Brigham Laboratory for Molecular Medicine (LMM). This study was approved by the Boston Children’s Hospital IRB (Protocol # IRB-P00041626).

### Genome Sequencing

For participants in the GS cohort, genomic DNA was extracted from peripheral blood, fragmented, adapter ligated, and barcoded. Library fragments were sequenced using 2x150 base paired-end Sequencing-By-Synthesis (SBS) chemistry and the Illumina NovaSeq sequencer by the Broad Clinical Laboratory (Burlington, MA). Sequence data were aligned to the GRCh38 assembly after discarding low-quality sequences. Illumina’s DRAGEN (Dynamic Read Analysis for GENomics, version 3.10.4) platform was used for demultiplexing, read mapping, genome alignment, read sorting, duplicate marking, and variant calling. Variant calls were processed through a filtration framework developed at the LMM^10,11^ that applies gene- and variant-level selection criteria to prioritize variants with potential clinical relevance, while minimizing the number requiring manual review.

### GUIDE filtration framework

The genomic screening approach used to filter and curate variants for the BabySeq study is the GUIDE (Gene curation Using variant-Initiated Dynamic Evidence review) framework. This approach allows for the evaluation of genes and variants in real-time when they are identified in an individual. The first step of the GUIDE framework follows a tiered approach to narrow down the gene set to only those with the potential to have sufficient evidence for disease causality. An initial gene set was assembled from ClinVar, the Human Gene Mutation Database (HGMD), and Online Mendelian Inheritance in Man (OMIM)^12–14^ and included 6,735 genes with at least one reported disease association. Genes not on this initial list had no documented association to human disease at the time of curation. This set was subsequently refined to 4,299 genes with stronger evidence for disease association using a combination of database-derived criteria (Figure 1). Genes were retained if they (1) had multiple independent pathogenic or likely pathogenic variant assertions in ClinVar, (2) had variants classified as disease-causing (DM) in HGMD, or (3) had supportive gene-disease association evidence in DisGeNET^15^ above a predefined threshold, as described previously^8^. These criteria prioritized genes most likely to have sufficient evidence for clinical reportability in the screening context, without needing a full gene-disease curation at the outset. This initial set of 4,299 filtered genes was used for the duration of the study.

**Figure 1.**
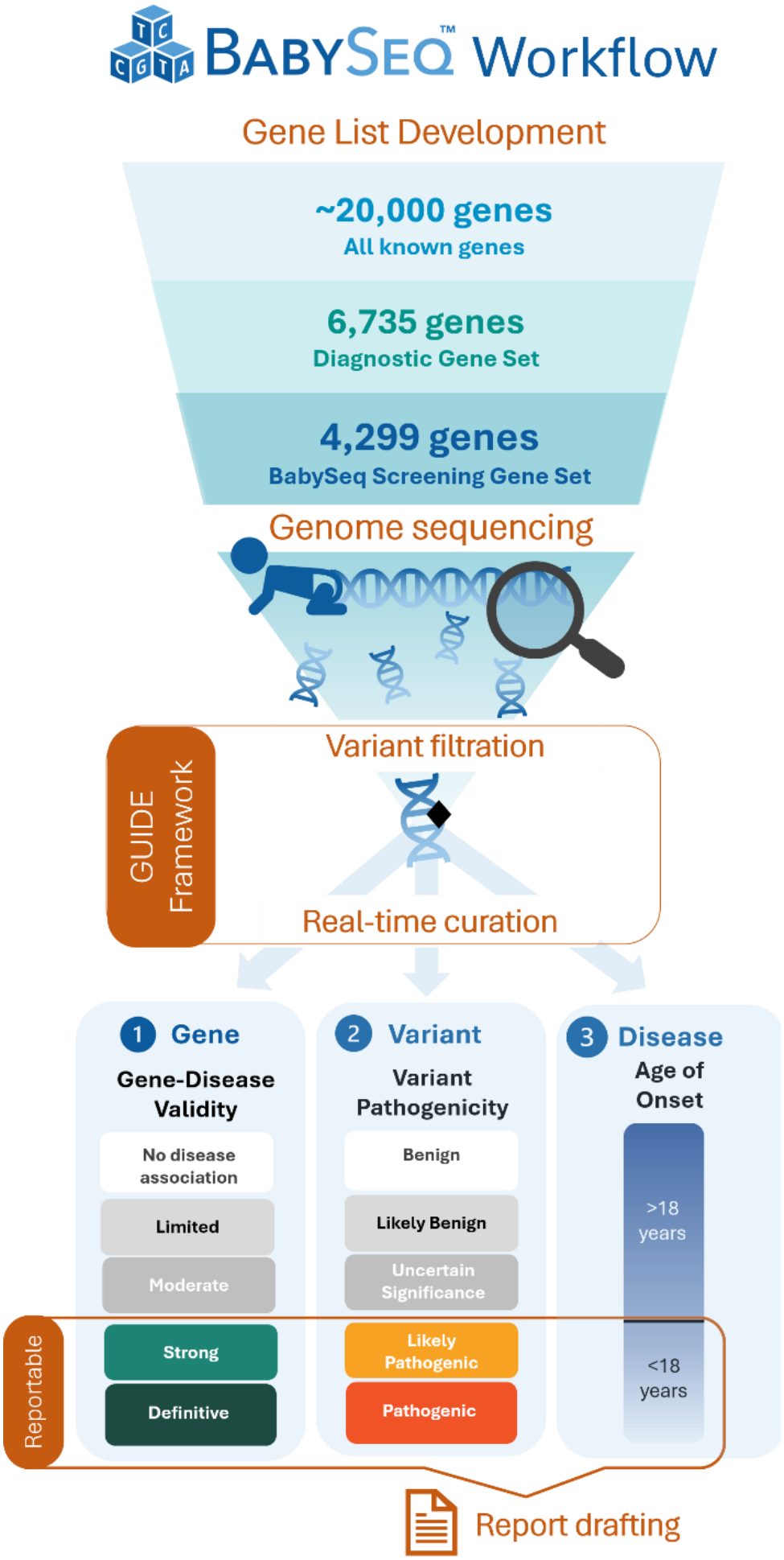
BabySeq workflow using the GUIDE filtration framework. At the beginning of the study, a set of genes was chosen to interrogate in all BabySeq participants. The diagnostic gene set of 6,735 genes includes all genes with annotations in ClinVar, HGMD and OMIM Level 3. The BabySeq screening gene set of 4,299 uses further refinement to include genes which are more likely to have sufficient data to be Strong or Definitive (see Methodology section for further details). Those 4,299 genes are interrogated for variants using the GUIDE framework described, and all variants passing filtration are reviewed and curated. Identified genes are variants are curated for gene-disease validity, variant pathogenicity and age of onset.

Participant variants present in these genes were filtered to identify those most likely to be classified as pathogenic and likely pathogenic, as previously described^7^. Candidate findings then underwent manual review by both a variant scientist and a geneticist to determine clinical relevance and reportability, with gene-disease validity assessments first performed in real-time to identify gene-disease associations meeting reportability criteria, followed by in-depth variant assessment of identified variants in those genes. This approach reduces reliance on a pre-curated gene list, allows for the inclusion of genes with newer disease associations, and limits gene level assessments only to those identified in patients.

### Gene and variant curation approach

Variant reportability was determined using both gene- and variant-level criteria. Gene-disease associations were evaluated using the Clinical Genome Resource (ClinGen) framework^16^, which incorporates evidence from the literature, such as case reports, segregation data, and functional studies to classify gene-disease associations as Definitive, Strong, Moderate, Limited, No association, Disputed, and Refuted. These classifications were used to determine whether a gene has sufficient evidence for clinical reporting at the time of review, recognizing that gene-disease classifications may change as additional evidence becomes available.

For the BabySeq Project, only Definitive or Strong gene-disease associations were considered reportable. Additionally, the associated condition was required to be of childhood-onset (defined as average age of onset <18 years) or be clinically actionable in childhood (defined as having an available treatment, surveillance strategy, or intervention before 18 years of age). Adult-onset conditions were reported if included in the American College of Medical Genetics and Genomics (ACMG) secondary findings recommendations (version 3.2)^9,17^.

Variants were classified based on the ACMG/Association of Molecular Pathology (AMP) guidelines with additional refinements from the ClinGen Sequence Variant Interpretation working group and variant curation expert panel (VCEP) rule adaptations, when applicable^16,18^. Consistent with recommendations for genomic screening ^1,8,17,19^, only Likely Pathogenic and Pathogenic variants were reported. Monogenic disease risks (MDR) and carrier status for recessive conditions were both included, though in distinct sections of the report.

### Comparison to other gNBS and carrier status programs

To evaluate the incremental yield of expanded gNBS using the GUIDE approach, all genes associated with reported MDR findings were compared to gene lists from 25 gNBS initiatives described previously by Minten et al^5^. These panels include between 134 and 613 genes (mean: 322). Carrier status variants were compared to the ACMG carrier screening recommendations^20^ (113 genes) and to four commercially available panels (Comprehensive Carrier Screening (Ambry Genetics), Foresight Carrier Screen (Myriad Genetics), Inheritest 500 Plus Panel (Labcorp Women’s Health) and Horizon Carrier Screening (Natera)). These commercial panels vary in size (range: 271-577 genes), and the gene content as accessed at the time of analysis is included in Supplemental Table 3. Descriptive statistics, including counts and proportions of reported genes, were used to quantify the incremental disease risk identified through the expanded gene approach.

### Comparison to ICoNS criteria

Genes associated with reported MDRs were evaluated using criteria established by the International Consortium on Newborn Sequencing (ICoNS) for inclusion in gNBS programs^8^. This guideline defines ten principles for gene selection in population-based genomic newborn screening, encompassing factors such as treatment availability and effectiveness, age of onset, disease severity, prevalence and penetrance, and clinical manifestations, among others. Each reported MDR finding was evaluated against these ten principles to determine whether it would meet the ICoNS criteria for inclusion in gNBS programs.

## Results

### Genes and variants reported in BabySeq participants

A total of 263 infants underwent genome sequencing and received genetic reports in this iteration of the BabySeq Project. Of these, 29 infants (11.0%) had one or more MDR finding reported and 238 (90.5%) had carrier status for at least one condition. The median total number of variants reported per individual was 2 (range: 0-7), the majority of which reflected carrier status findings. In total, 487 unique variants in 357 unique genes were reported as either MDR or carrier status findings.

### Monogenic disease risk

Among the 29 infants with MDR findings, 22 unique variants across 15 genes were identified, including one recessive MDR and three individuals with two MDRs (Figure 2). The majority of these were associated with childhood-onset conditions or conditions with available management or screening options in childhood. Two MDRs (one each in *BRCA1* and *TTR*) were associated with adult-onset conditions and were reported in accordance with ACMG secondary findings recommendations. Specific variant information can be found in Table 1.

**Figure 2.**
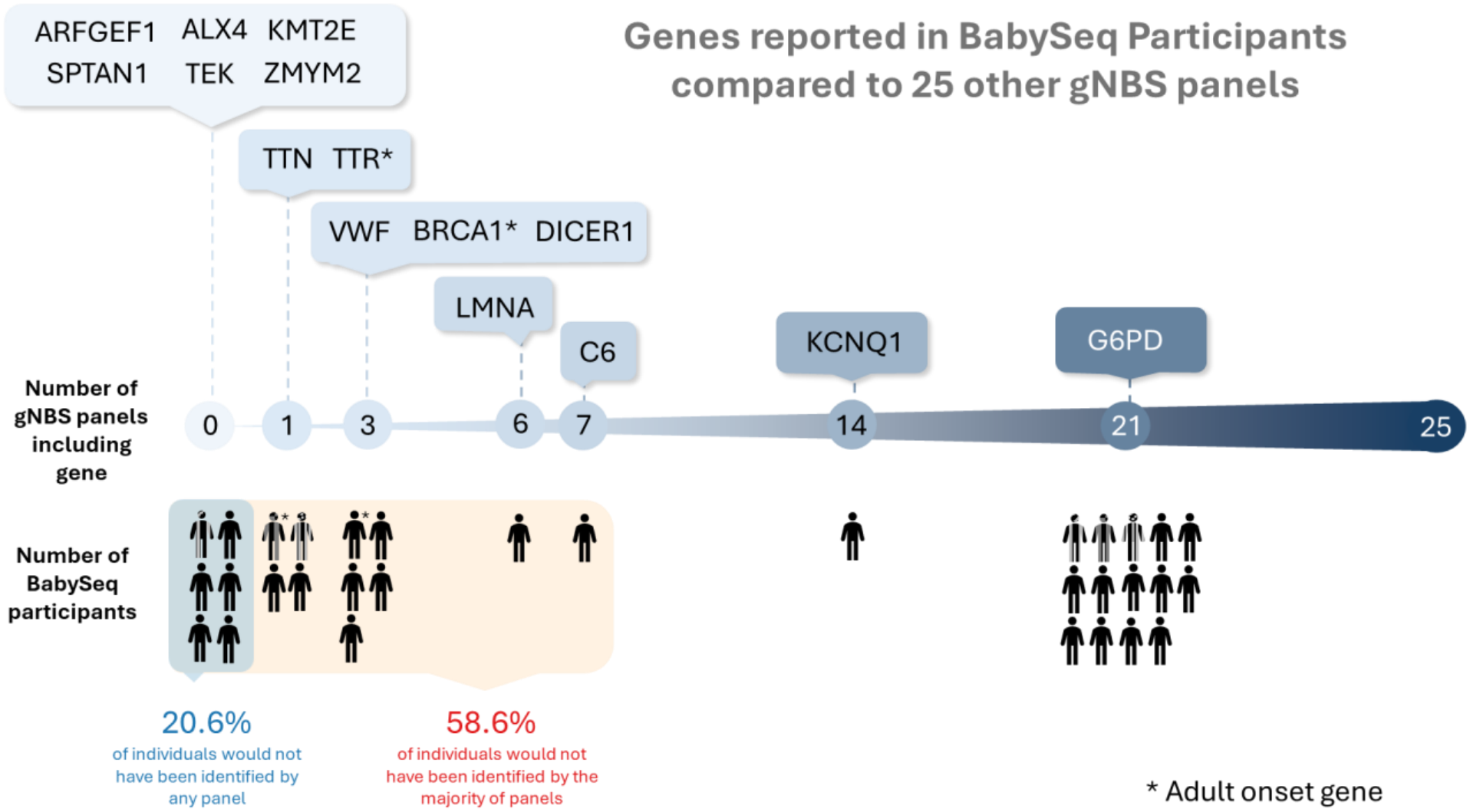
Comparison of MDR genes identified in the second iteration of BabySeq participants with other gNBS initiatives. The number displayed in the horizontal bar shows the number of other gNBS initiatives that include the gene in their gene list.Patterned individuals have variants in two genes, including 3 individuals who were hemizygous for a G6PD variant and heterozygous for variants in the *TTN*, *TTR* or *SPTAN1* genes respectively. The individual with an MDR finding in the *C6* gene had two variants identified; phasing was not determined.

**Table 1.** Reported variants associated to monogenic conditions.

| **Gene** | **Variant Nomenclature** | **Inheritance** | **Allele State** | **Disease Association** | **# Of Individuals Reported** |
|---|---|---|---|---|---|
| ***G6PD*** | NM_000402.4: c.292G>A (p.Val98Met) | XL | (1 homozygous, 10 hemizygous) | Glucose-6-phosphate-dehydrogenase deficiency | 11 |
| ***VWF*** | NM_000552.5: c.3797C>T (p.Pro1266Leu) | AD | heterozygous | von Willebrand disease type 2B | 2 |
| ***ALX4*** | NM_021926.4:<br>c. 254delG<br>p.Gly85AlafsX96 | AD | heterozygous | Enlarged parietal foramina | 1 |
| ***ARFGEF1*** | NM_006421.5: c.1203+1G>T | AD | heterozygous | ARFGEF1-associated neurodevelopmental disorder | 1 |
| ***BRCA1*** | NM_007294.4: c.5095C>T (p.Arg1699Trp) | AD | heterozygous | Hereditary breast and ovarian cancer | 1 |
| ***C6*** | NM_000065.5: c.1879delG (p.Asp627ThrfsX4) | AR | heterozygous | Complement component 6 deficiency | 1* |
| ***C6*** | NM_000065.5: c.821delA (p.Gln274ArgfsX46) | AR | heterozygous | Complement component 6 deficiency | 1* |
| ***DICER1*** | NM_001395682.1: c.2436+1dupG | AD | heterozygous | DICER1 tumor predisposition | 1 |
| ***G6PD*** | NM_000402.4: c.1478G>A (p.Arg493His) | XL | hemizygous | Glucose-6-phosphate-dehydrogenase deficiency | 1 |
| ***G6PD*** | NM_000402.4:<br>1093G>A<br>p.Ala365Thr | XL | homozygous | Glucose-6-phosphate-dehydrogenase deficiency | 1 |
| ***G6PD*** | NM_000402.4:<br>c.934G>C (p.Asp312His) | XL | hemizygous | Glucose-6-phosphate-dehydrogenase deficiency | 1 |
| ***KCNQ1*** | NM_000218.3: c.674C>T (p.Ser225Leu) | AD | heterozygous | Familial long QT syndrome | 1 |
| ***KMT2E*** | NM_182931.3:<br>c. 544_545insG<br>(p. P.Glu182GlyfsX7) | AD | heterozygous | KMT2E-related neurodevelopmental disorder | 1 |
| ***LMNA*** | NM_170707.4:<br>c.646C>T (p.Arg216Cys) | AD | heterozygous | LMNA-related dilated cardiomyopathy | 1 |
| ***SPTAN1*** | NM_001375318.1: c.254_255delAA (p.Lys85ArgfsX16) | AD | heterozygous | Distal hereditary motor neuropathy | 1 |
| ***TEK*** | NM_000459.5: c.1403_1404insT (p.Glu468AspfsX20) | AD | heterozygous | Primary glaucoma | 1 |
| ***TTN*** | NM_001267550.2 c.86441delA (p.Asn28814MetfsX12) | AD | heterozygous | Dilated cardiomyopathy | 1 |
| ***TTN*** | NM_001267550.2 c.86821+2T>A | AD | heterozygous | Dilated cardiomyopathy | 1 |
| ***TTN*** | NM_001267550.2 c.100825C>T (p.Arg33609X) | AD | heterozygous | Dilated cardiomyopathy | 1 |
| ***TTR*** | NM_000371.4<br>c.424G>A<br>(p.Val142Ile) | AD | heterozygous | Transthyretin amyloidosis | 1 |
| ***VWF*** | NM_000552.5<br>c. 4195C>T<br>(p.Arg1399Cys) | AD | heterozygous | von Willebrand disease type 2 | 1 |
| ***ZMYM2*** | NM_001353162.3:<br>c.421C>T<br>(p.Arg141X) | AD | heterozygous | ZMYM2–associated disorder | 1 |

AD, Autosomal Dominant; AR, Autosomal Recessive; XL, X-linked
\*One individual carried both variants in the heterozygous state.

## Data Availability

All data produced in the present study are available upon reasonable request to the authors.

## Acknowledgements

This work was supported by grant U01TR003201 from the National Center for Advancing Translational Sciences.

The 15 genes with reportable MDR variants were compared to 25 previously described gNBS initiatives reported in Minten et. al^5^. Six genes (40.0%) reported in BabySeq participants were not included in any other panel (*ALX4*, *ARFGEF1*, *KMT2E*, *SPTAN1*, *TEK*, and *ZMYM2*) and an additional 7 genes (46.7%) were included in seven or less of the 25 panels (Figure 2). Overall, 86.7% (13/15) of the reported MDR-associated genes would not have been captured by the majority of published panels and 73.3% (11/15) would have been captured by 3 or fewer panels. Additionally, no gene was included on all panels. The adult-onset MDRs (*BRCA1* and *TTR*) were present on 3 and 1 panel(s) respectively.

At the participant level, this corresponds to 6 infants (20.7%) with MDR findings that would not have been identified by any other panel and 17 (58.6%) infants with findings that would have only been identified by 7 or fewer panels (Figure 2). Because gNBS initiatives differ in scope and inclusion of adult-onset conditions, we also restricted the analysis to childhood-onset MDR findings to enable a more comparable assessment across studies. When excluding the two adult-onset findings, 84.6% (11/13) genes and 53.6% (15/28) of infants with MDR variants would not have been captured by the majority of panels. This set of participants includes one infant with an adult-onset finding who was included due to also having a childhood-onset finding.

## Comparison of MDRs to ICoNS Criteria

We next assessed whether the 15 unique genes and the specific variants identified in our cohort met the ICoNS gene-selection criteria for inclusion in gNBS programs (Table 2). Overall, 93.3% (14/15) of genes fulfilled ICoNS criteria for at least one gene-disease association.

**Table 2.** Analysis of ICONS gene list subcommittee criteria for inclusion in gNBS programs of the genes and their variants reported in BabySeq.

| ***Gene*** | **Reported Disease** | **1. Variants should be associated with a disease for which treatment or surveillance should be initiated before age 5.** | **2. Disorders should have a treatment that greatly improves the severity of disease.** | **3. Variants associated with mild differences in body structure and/or function should not be reported (severity)** | **4. Variants should be included, even if the associated disorder is unlikely to escape detection by a clinical team.** | **6. Variants with incomplete penetrance should only be reported if there is a non-genetic confirmatory test expected to be positive before initiation of treatment, or if the disease surveillance or management presents minimal risk** | **Gene Fulfills criteria?** | **Variant Fulfills criteria?** |
|---|---|---|---|---|---|---|---|---|
| *ALX4* | Enlarged parietal foramina | Rarely necessary | Yes (surgery) | Typically benign, rarely moderate | Unlikely | Yes. Physical exam and skull imaging. Minimal risk. | Yes (Frontonasal dysplasia type 2) | No |
| *ARFGEF1* | ARFGEF1-associated neurodevelopmental disorder | Yes | Supportive therapies | Moderate to severe | Partial | Yes. Can be clinically confirmed | Yes | Yes |
| *BRCA1* | Hereditary breast and ovarian cancer | No | Yes | Severe | Likely | Yes. Imaging and lab | Yes (Fanconi anemia) | No |
| *C6* | Complement component 6 deficiency | Yes | Yes | Severe | Likely | Yes. Lab | Yes | Yes |
| *DICER1* | DICER1 tumor predisposition | Yes | Yes | Potentially severe | Likely | Yes. Imaging | Yes | Yes |
| *G6PD* | Glucose-6-phosphate-dehydrogenase deficiency | Yes | Avoidance of triggers | Mild to moderate | Partial | Yes. Lab | Yes | Yes |
| *KCNQ1* | Familial long QT syndrome | Yes | Yes | Moderate to severe | Partial | Yes. ECG. | Yes | Yes |
| *KMT2E* | KMT2E-related neurodevelopmental disorder | Yes | Yes, symptomatic | Mild to moderate | Likely | Yes. No biomarker. Low risk therapies | Yes | Yes |
| *LMNA* | LMNA-related dilated cardiomyopathy | No | Yes | Severe | Likely | Yes.ECG/Holter/echo/MRI | Yes (Severe early-onset laminopathies ) | No |
| *SPTAN1* | Distal hereditary motor neuropathy | Yes | Yes | Moderate to severe | Partial | Yes. EEG and MRI | Yes | Yes |
| *TEK* | Primary glaucoma | Yes | Yes | Moderate to severe | Unlikely | Yes. Ophthalmologic examination | Yes | Yes |
| *TTN* | Dilated cardiomyopathy | Rarely necessary | Yes | Moderate to severe | Partial | Yes. Echocardiography, ECG, and cardiac MRI | Yes (Severe early-onset titinopathies) | No |
| *TTR* | Transthyretin amyloidosis | No | Yes | Severe | Partial | Yes. Amyloid detection (biopsy or PYP scintigraphy | No | NA |
| *VWF* | von Willebrand disease type 2 | Yes | Yes | Mild to moderate | Partial | Yes. Lab | Yes | Yes |
| *ZMYM2* | ZMYM2–associated disorder | Yes | Yes, symptomatic | Mild to moderate | Partial | Yes. No biomarker. Low risk therapies | Yes | Yes |

Notably, all six genes identified in this cohort that were not represented on any other gNBS panel (*ALX4*, *ARFGEF1*, *KMT2E*, *SPTAN1*, *TEK*, and *ZMYM2*) met ICoNS criteria for gene-disease association. However, meeting criteria at the gene level did not necessarily mean that the specific variants identified in these genes met ICoNS criteria. Four genes (*BRCA1*, *LMNA*, *ALX4*, and *TTN*) met ICoNS criteria for at least one gene-disease association, but not for the specific BabySeq findings. For *BRCA1* and *TTN*, the genes met criteria when considering biallelic variants associated with pediatric-onset gene-related conditions such as Fanconi anemia or TTN-related myopathy, respectively. However, the variants identified in our cohort were single heterozygous findings associated with adult-onset breast and ovarian cancer susceptibility (*BRCA1*) or dilated cardiomyopathy (*TTN*). Similarly, although some variants in *LMNA* and *ALX4* are highly penetrant or associated with early-onset disease, the variants reported in this study are associated with mild (*ALX4*) or adult-onset (*LMNA*) disease. In contrast, *TTR* did not meet ICoNS criteria at the gene level, as its associated disease manifestations do not typically occur in childhood. Thus, when evaluated in the context of the specific BabySeq findings, 66.7% (10/15) of genes met ICoNS criteria for gene inclusion in gNBS. Of note, *BRCA1*, *LMNA*, *TTN*, and *TTR* are included in the ACMG secondary findings recommendations, under which return of pathogenic variants may be considered even in pediatric contexts^21^.

## Carrier Status Findings

Unlike the majority of gNBS initiatives, BabySeq Project reports carrier status findings for recessive childhood-onset or childhood-actionable conditions. Among participants, 90.5% (238/263) of infants had at least one carrier variant, with a median of 2 variants per individual (range: 0-7). In total, 472 unique variants were reported for carrier status in 347 genes.

Of the 347 unique genes with carrier status findings, 21.9% (76/347) were associated with metabolic disorders, 17.6% (61/347) with neurological conditions, 10.4% (36/347) with ophthalmological conditions, 9.2% (32/347) with endocrine conditions, and the remaining 40.9% (142/347) with other conditions (Supplemental Figure 2). Frequently reported genes and variants for carrier status are summarized in Supplemental Tables 1 and 2.

## Comparison to the ACMG and commercial carrier panels

Of the 347 carrier status genes, only 13.8% (48/347) were included in the ACMG recommended carrier screening list. Among commercial panels, overlap of reported BabySeq carrier status genes ranged from 28.5% to 41.1%, with Inheritest showing the highest overlap (41.1%, 143/347), followed by Ambry Comprehensive (34.0%, 118/347), Horizon (33.7%, 117/347), and Foresight (28.5%, 99/347). Overall, 24.8% (86/347) of reported carrier status genes were represented across all four panels, whereas 55.0% (191/347) were not included in any panel (Supplementary Figure 3). Looking at the total carrier status variants returned to participants, 21.3% (129/606) would have been identified in the ACMG recommended carrier screening list, while 41.9% (254/606) would have been identified in Inheritest, 39.4% (239/606) in Ambry Comprehensive, 39.1% (237/606) in Horizon, and 36.6% (222/606) in Foresight.

## Curations for genes identified in BabySeq participants

During the course of the study, our GUIDE framework enabled the evaluation of gene-disease associations for 1,035 genes in which potentially reportable variants were identified in participants. The resulting set was then divided into three curation tiers: (1) Definitive or Strong (793 genes, 76.6%), (2) Moderate (111 genes, 10.7%), and (3) Limited and below or Other (131 genes, 12.7%) (Figure 3 and Supplementary File 2). Genes with multiple disease associations were categorized according to their highest level of evidence; e,g., those with at least one Definitive or Strong association were assigned to that category. Among Definitive or Strong genes, the most common disease categories were neurology (228/1035, 22.0%) and metabolism (155/1035, 15.0%), as defined by Minten et. al^2^. The full distribution of associated disease categories is depicted in Supplemental Figure 1.

**Figure 3.**
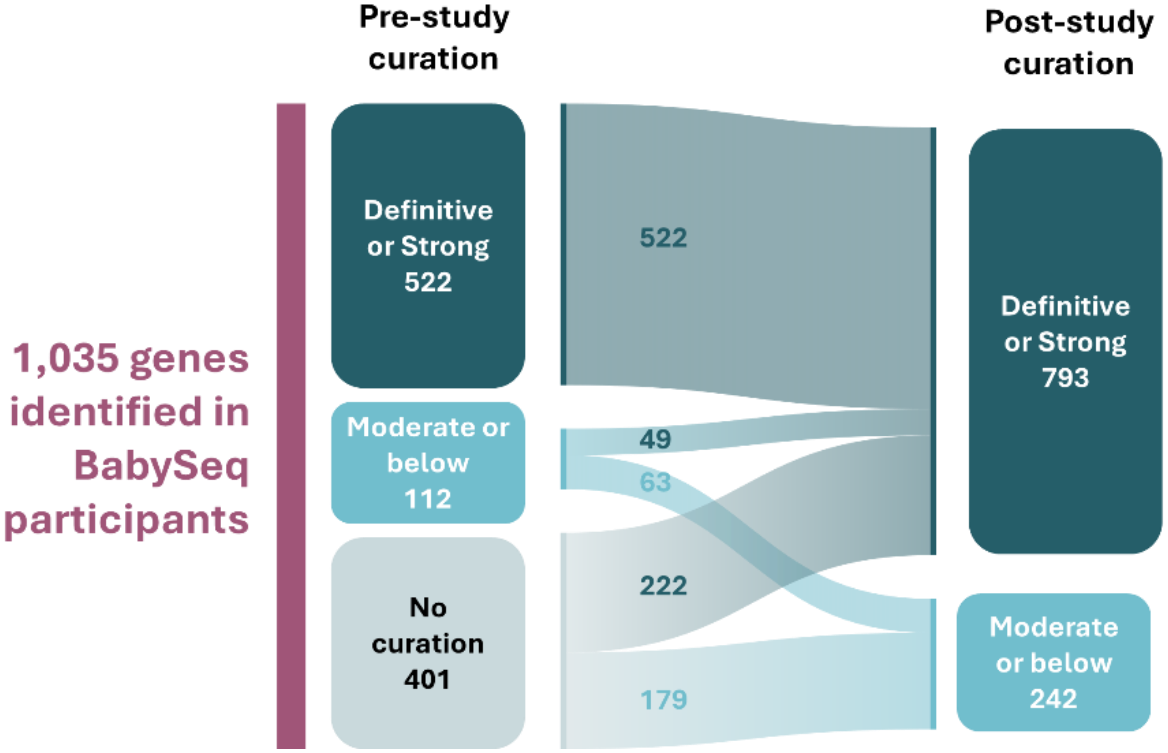
Changes in gene-disease association strength as a result of curation through the BabySeq study. 1,035 genes were identified in BabySeq participants throughout the study. 522 genes were classified as Definitive or Strong before identification, 112 were Moderate or below before identification and 401 had no previous curation. All genes were curated, and the resulting classifications are shown in the Post Study curation column.

When comparing the curation status of these 1,035 genes before and after study evaluation, 26% (271/1,035) became reportable as a result of curation through the study. Of these genes that were upgraded to Definitive or Strong, 18% (49/271) were previously Moderate or below and 82% (222/271) had no prior curation (Figure 3). We also compared these identified genes to the other gNBS panels described previously. We found that 58.2% (603/1,035) of these genes were not present on any other panel, including 48.8% (387/793) of the genes curated as Definitive or Strong.

## Discussion

Determining which genes and variants are clinically relevant to an asymptomatic individual remains a fundamental challenge in genomic screening, given the large volume of data generated by genome sequencing and absence of a specific phenotype to guide interpretation. Current newborn and carrier screening approaches typically address this challenge by restricting analysis to predefined gene or variant lists, though the number of genes included varies substantially across programs and laboratories. While a gene list simplifies interpretation, upfront gene selection and ongoing revision are required as gene-disease evidence evolves.

The BabySeq Project applies a broader genomic screening strategy by reporting all medically relevant findings in childhood regardless of actionability, thereby enabling evaluation of the potential value of a comprehensive approach to newborn genomic screening. The GUIDE framework supports this approach by enabling the curation of genes at the time a variant is identified in a participant, rather than requiring the upfront curation of every gene. This expands the potential range of disease risks that can be evaluated beyond limited panel approaches while minimizing upfront curation effort.

This approach identified monogenic disease risk findings at a substantially higher rate than has been reported by predefined panel-based gNBS initiatives, which typically report screen-positive rates of approximately 1–4%^23–26^. In this cohort of 263 infants, MDR findings were identified in 11.0% of infants, including 10.6% childhood onset and 0.8% from a limited set of adult onset MDRs, (with one individual having findings in both categories). These findings are broadly consistent with the first iteration of BabySeq, which reported risks of childhood-onset disease and actionable adult-onset disease in 9.4% and 3.5% of enrolled newborns, respectively^22^, although differences in cohort composition and the small number of adult-onset findings may have contributed to variability of results. Accordingly, the rate of MDR identified in BabySeq is approximately three- to ten-fold higher than that reported by other gNBS efforts. These differences suggest that broader analytic strategies may increase the number of detectable MDR findings, although comparisons across programs are influenced by differences in gene inclusion criteria, reporting frameworks, and study design. These findings are in line with previously reported findings showing increased disease risk detection rate in a pediatric setting using genome screening as compared to a panel approach^27^.

Consistent with this, comparison to 25 previously described gNBS initiatives, showed that a substantial proportion of MDR findings in BabySeq participants (58.6%, 17/29) would not have been captured by most existing newborn sequencing panels (represented by 7 or fewer panels), including a subset of genes absent from every panel evaluated. At the cohort level, this corresponds to 2.3% (6/263) of infants with findings that were not represented in any other panel, and 6.4% (17/263) that would have been missed by the majority of panels. These findings illustrate the potential for broader genomic approaches to identify disease risk that may be missed when analysis is restricted to predefined gene lists.

Crucially, this additional yield was not driven by findings outside the scope of newborn screening, as the majority of MDR findings were broadly consistent with the proposed ICoNS framework for gNBS implementation. This was most pronounced among findings unique to the expanded approach, as each of the 6 of the genes with MDRs that were not represented on any other gNBS panel met ICoNS gene selection criteria. Although the BabySeq study used broader criteria for return than other gNBS initiatives, this finding suggests that the additional disease risks identified through GUIDE included disease risks considered appropriate for genomic newborn screening. The majority of discordant findings (i.e. *BRCA1, LMNA, TTN* and *TTR*) largely reflect intentional differences in reporting scope, particularly the inclusion of ACMG secondary findings representing conditions beyond the scope of current ICoNS recommendations.

Realizing this expanded yield at scale depends on how the underlying genes are curated. This study demonstrates the value of on-demand gene curation both for enhancing disease risk identification and feasibility of implementation. Gene-disease evaluation was initiated only when candidate variants were identified in participants, allowing resources to be focused on 1,035 genes with potential clinical relevance. Of these genes, 26% became reportable as a result of active curation during the study, including genes upgraded from Moderate or Limited evidence as well as genes with no prior curation. This illustrates both the dynamic nature of gene-disease associations and the potential value of reviewing the literature at the time of analysis, especially for Moderate or Limited associations which are most likely to change with emerging evidence The fact that most genes in the initial 4,299 gene set did not have candidate variants identified during the study further demonstrates the potential to reduce the need for comprehensive upfront curation although the time and resource savings were not directly measured in this study. This burden could be reduced further if future initiatives limit curation to only genes related to MDR findings and filter on inheritance pattern. Importantly, the study also generated gene-disease curations for these 1,035 genes (Supplementary File 2), providing a resource that may support the development and refinement of future genomic screening panels.

This same on-demand curation process also supported the return of carrier status results, one of BabySeq’s key distinctions from most gNBS initiatives. To date, only one other pilot gNBS study in China has incorporated carrier status into its reporting scope^28^. Professional guidelines from the American Academy of Pediatrics (AAP), the ACMG, and the American Society of Human Genetics (ASHG) generally recommend against targeted carrier testing in children^29,30^, and ICoNS advises exclusion of findings with only reproductive implications^8^. However, previous data from the BabySeq Project show that the majority of parents have reported interest in receiving these results^31^, and carrier status findings may be helpful in future reproductive planning for the family^27^. BabySeq identified carrier status in 90.5% of infants, consistent with the first iteration of BabySeq, which identified carrier status in 88% of infants. The majority of genes associated with carrier findings (86.2%) are not included in the ACMG-recommended pre-conception screening list, largely because they do not meet current inclusion criteria related to disease prevalence or penetrance. Similarly, more than half of the carrier findings (55.0%) were absent from all evaluated commercial panels, including those with expanded gene content. This limits the immediate clinical utility of some results, particularly when parental screening options are unavailable, though continued expansion of carrier screening panels and the growing availability of targeted gene assessment may increase their relevance over time. Any potential benefit must still be weighed against the added analytic burden and the uncertain utility of carrier status information in the newborn period, underscoring the need for continued research to define best practices.

It is important to note the limitations of this study. Comparisons to other gNBS programs are complicated by intentional differences in scope, particularly Babyseq’s inclusion of adult-onset secondary findings. Additionally, these comparisons were based on gene content and do not directly assess whether individual variants would have been detected or reported by those assays. The sample size also limits the generalizability of these findings, particularly given that the yield of individual genes and variants may vary across populations. Additionally, follow-up is ongoing, and therefore clinical outcomes or direct clinical utility of the reported MDR findings cannot yet be assessed. Finally, while gene-curation was performed in real time, the initial 4,299 gene set remained fixed throughout the course of the study. Therefore genes that were not included in this initial set but subsequently gained sufficient additional evidence for disease association would not have been evaluated.

In summary, an expanded gNBS approach using the GUIDE framework enables identification of meaningful monogenic disease risks beyond those represented in predefined gene panels. Importantly, the additional disease risks identified through this broader approach were largely consistent with emerging ICoNS reportability criteria for genomic newborn screening, while findings outside those criteria largely reflected differences in reporting scope. This expanded scope is made possible by dynamic, on-demand gene curation at the time of variant detection, reducing the need for extensive upfront curation while incorporating the most current evidence available at the time of analysis. As gNBS evolves, approaches that extend beyond fixed gene panels may enable more comprehensive identification of clinically relevant genetic risk, although broader implementation will require further consideration of the feasibility, resources, and appropriate scope of genomic findings returned in the newborn period.

## Contribution List

Conceptualization –HZ, MSL, RCG, IH, AN, JMGDA-C, NG Investigation –HZ, AN, JMGDA-C, MSL, Formal analysis –AN, JMGDA-C, Supervision –HZ, MSL, Resources –TM, NG, KM, Visualization –AN, JMGDA-C, Writing –original draft –AN, JMGDA-C, HZ, Writing –review and editing –all authors

## Supplemental Figures

**Supplemental Figure 1.**
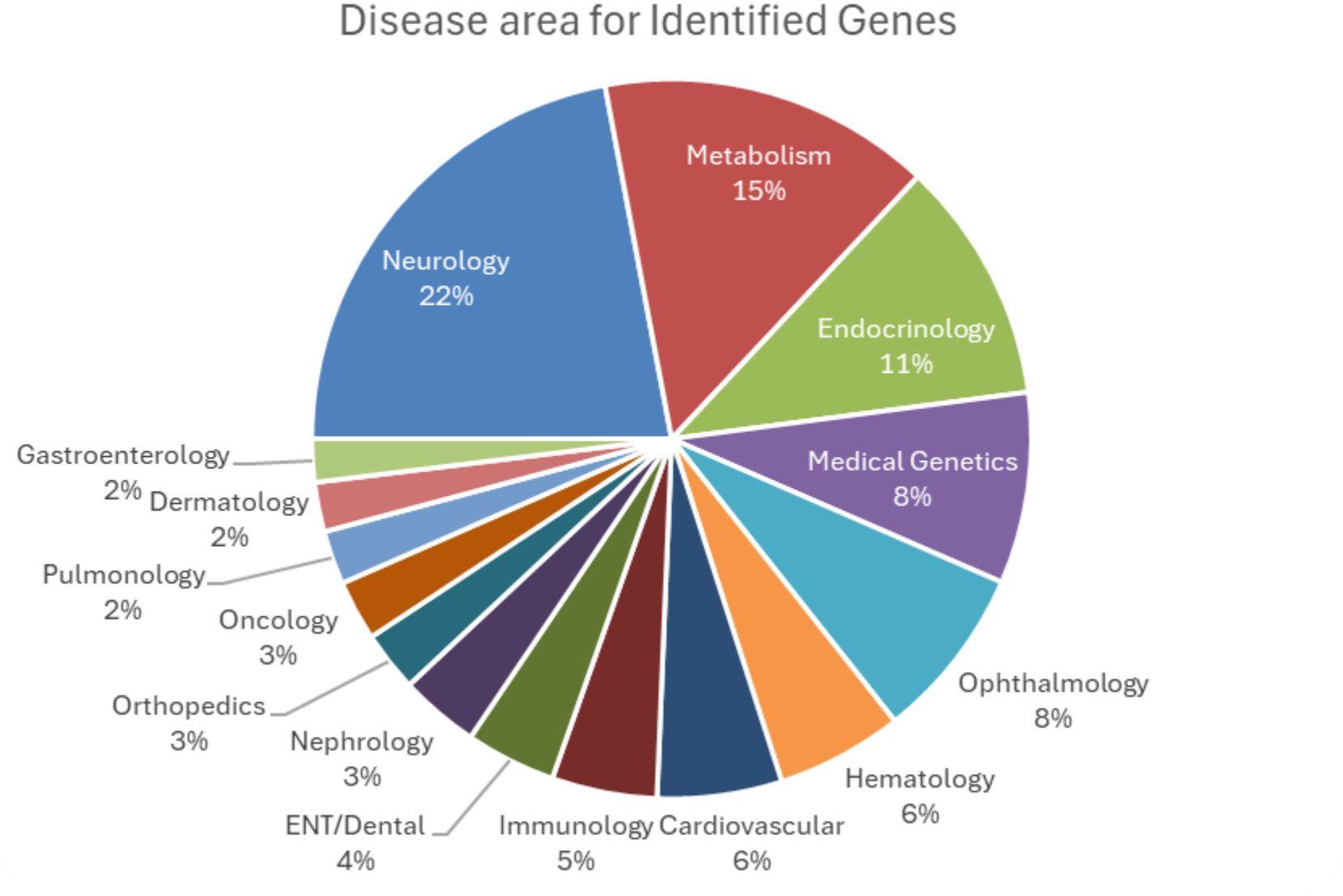
Distribution of disease area for all identified genes (n=1,035)

**Supplemental Figure 2.**
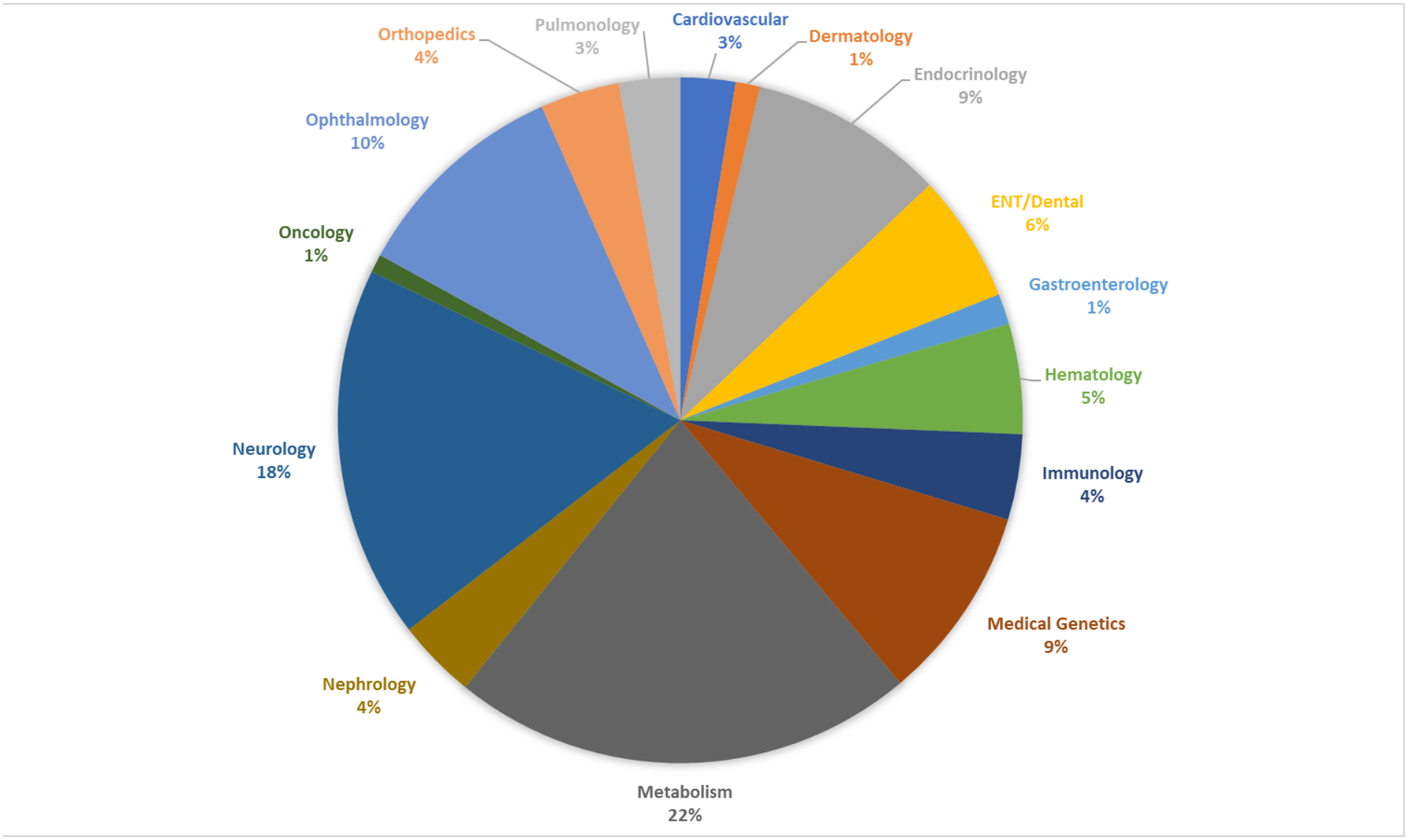
Distribution of Disease area for Carrier Status genes.

**Supplemental Figure 3.**
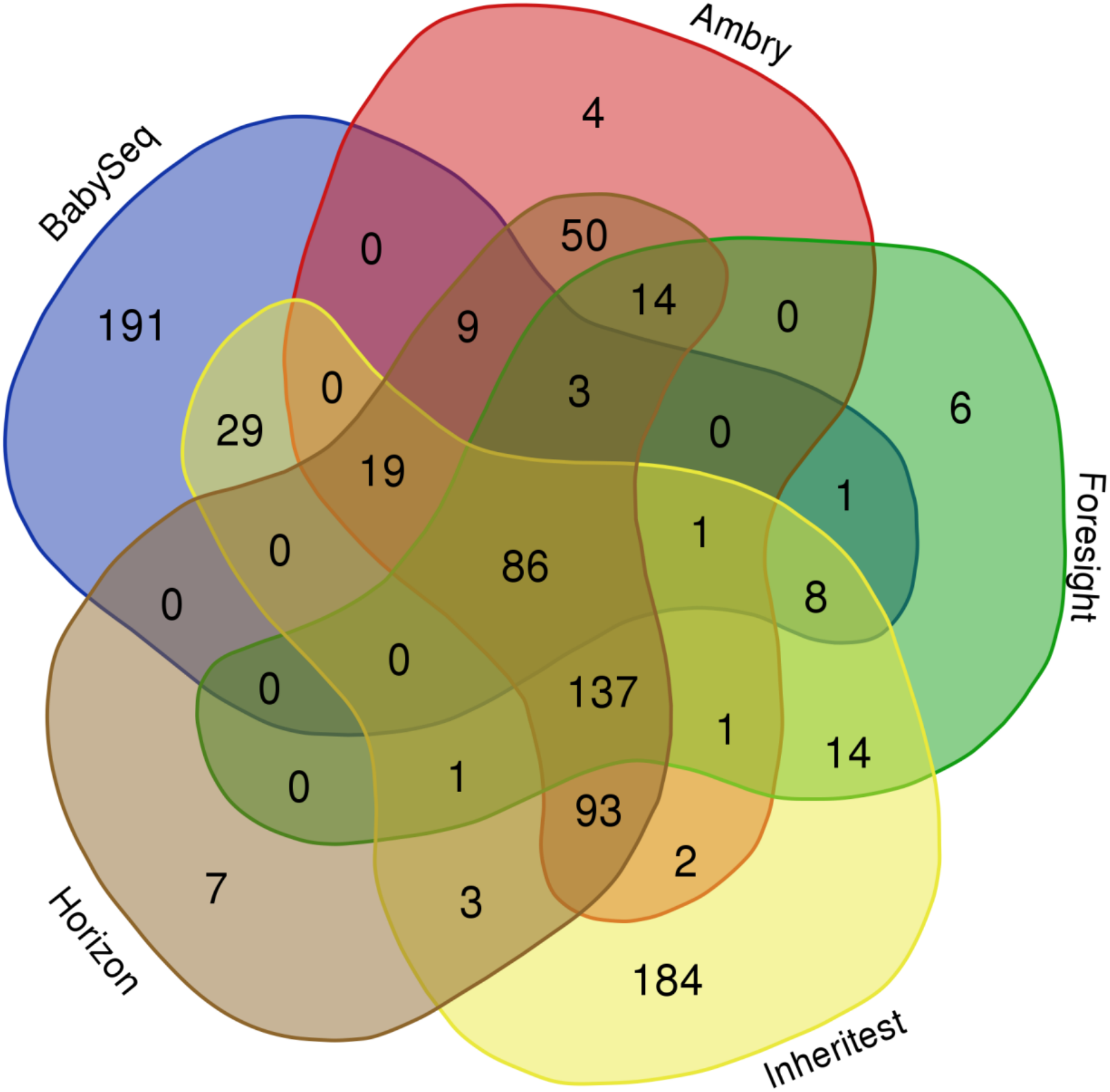
Venn Diagram displaying the overlap between BabySeq set of detected carrier status genes and commercial panels gene lists.

**Supplemental Table 1.** Most frequently reported genes in carriers.

| **Gene** | **Disease** | **N** |
|---|---|---|
| ***FECH*** | Autosomal erythropoietic protoporphyria | 35 |
| ***HBB*** | Sickle Cell Disease | 19 |
| ***G6PD*** | Glucose-6-phosphate-dehydrogenase deficiency | 16 |
| ***GJB2*** | Non-syndromic genetic hearing loss | 13 |
| ***ABCA4*** | Stargardt disease | 12 |
| ***WNT10A*** | Tooth agenesis, X-linked | 8 |
| ***CFTR*** | Cystic Fibrosis | 7 |
| ***BTD*** | Biotinidase deficiency | 6 |
| ***TYR*** | Oculocutaneous albinism | 6 |
| ***RBM8A*** | Thrombocytopenia-Absent Radius (TAR) syndrome | 6 |
| ***PAH*** | Phenylketonuria | 6 |
| ***BCHE*** | Butyrylcholinesterase deficiency | 6 |

**Supplemental Table 2.** Most frequently reported variants in carriers.

| **Gene** | **Variant** | **Classification** | **N** |
|---|---|---|---|
| ***FECH*** | 333-48T>C | Pathogenic | 35 |
| ***HBB*** | c.20A>T (p.Glu7Val) | Pathogenic | 15 |
| ***G6PD*** | c.292G>A (p.Val98Met) | Pathogenic | 14 |
| ***BTD*** | c.1270G>C (p.Asp424His) | Pathogenic | 6 |
| ***WNT10A*** | c. 682T>A (p.Phe228Ile) | Pathogenic | 6 |
| ***RBM8A*** | c.-21G>A | Pathogenic | 6 |
| ***GJB2*** | c.101T>C (p.Met34Thr) | Pathogenic | 5 |
| ***BCHE*** | c.293A>G (p.Asp98Gly) | Pathogenic | 5 |
| ***ABCA4*** | c. 6320G>A (p.Arg2107His) | Likely Pathogenic | 4 |
| ***ACADS*** | c.529T>C (p.Trp177Arg) | Likely Pathogenic | 4 |
| ***ACY1*** | c. 1057C>T (p.Ser192ArgfsX64) | Pathogenic | 4 |
| ***C6*** | c.1879delG(p.Asp627ThrfsX4) | Pathogenic | 4 |

